# A free, ready-made tool forecast Lassa fever cases in Nigeria more accurately than simple statistical methods: a retrospective evaluation of data from 2020 to 2026

**DOI:** 10.64898/2026.12.23.26370777

**Authors:** Samson Ikenna Abanni, Bifom Melwin Ekure, Muzammil Yaqub Sulaiman

## Abstract

**Background:** Forecasts of Lassa fever a few weeks ahead could help health teams position beds, staff and supplies, but conventional forecasting needs statistical skills that many teams lack. We tested whether Chronos-3, a free pretrained model used with no local training, could close this gap.

**Methods:** We used Nigeria Centre for Disease Control and Prevention weekly confirmed cases from January 2020 to November 2026 (358 weeks): nationally, for four high-burden states and for the remaining states combined. Over 199 past weeks, we forecast 1 to 4 weeks ahead from earlier cases only, comparing Chronos-3 with repeating last week’s count and four statistical models.

**Results:** Chronos-3 was more accurate than both repeating last week’s count and a fixed seasonal ARIMA model in all six series, cutting forecast error by 22–40% and 7–15% respectively (the latter significant nationally and in Ondo, Bauchi and Taraba). It rivalled even the best statistical model for each series, chosen with unrealistic hindsight: its error ranged from 14% lower to 3% higher. In Bauchi, where cases rose from 52 in 2020 to 297 in 2025, it beat every statistical approach. Its main weakness was in waning outbreaks, where it was less accurate than the best statistical model in five of six series.

**Conclusion:** Without local model-building or licence fees, a free tool produced Lassa fever forecasts that compete with the best conventional models. This puts early-warning forecasting within reach of state and hospital teams in Nigeria. Real-time testing, especially as outbreaks decline, is the next step.

**Plain-language summary:** Lassa fever returns to Nigeria every dry season. If health teams could see a few weeks ahead, they could prepare beds, staff, protective equipment and medicines in time. Good forecasting models exist, but someone has to build and maintain them. We tested a free, ready-made forecasting model, Chronos-3, that runs on a laptop and needs no training on local data. For forecasts of 1 to 4 weeks it was clearly better than assuming that next week will look like this week, better than one commonly used statistical model, and about level with the best of four statistical models. It was weaker in most places when an outbreak was dying down, when it tended to expect too many cases, and we could not show that it or any other method can predict the size of a whole season. It could support weekly planning alongside the judgement of surveillance officers. It should first be tested live, week by week, and it does not replace official outbreak alerts.

**Terms used in this paper:** **Box 1**. Terms in plain words

| **Term** | **Meaning** |
|---|---|
| Pretrained (foundation) model | A forecasting model already trained by its developers on very many series, and used as it is. |
| Zero-shot | Forecasting a series the model has never been trained on, with no local fitting. |
| Persistence | The simplest forecast: the coming weeks will equal the last reported week. |
| SARIMA | Seasonal autoregressive integrated moving average, a standard statistical model for seasonal series. |
| Weighted interval score (WIS) | One number for the error of a forecast given as ranges. It is in cases per week, and lower is better. |
| Relative WIS | The WIS of one method divided by that of another. Below 1, the first method is more accurate. |
| 80% forecast range | A range that should contain the true count about 8 times in 10. |
| Brier score | The error of a forecast probability, from 0 (perfect) to 1. |
| Ensemble | A forecast made by averaging the forecasts of several models. |

## 1. Introduction

Lassa fever is a long-standing public health concern in West Africa [1] and is endemic in Nigeria [2]. The rodent host *Mastomys natalensis* has a fundamental role in driving human infection [1]. Between 2018 and 2020 Nigeria recorded what were then its highest annual case counts, rising from 633 confirmed cases in 2018 to 1189 in 2020 across 29 states [1]. The outbreak that ran from the end of 2017 through May 2018 was, at the time, the largest the country had recorded [3]. The disease is often fatal. Fatalities occur in around 20% of severe cases [1]; between 1 January and 6 May 2018, 25.1% of laboratory-confirmed cases died [3]; and in national surveillance data, 17.4% of confirmed cases with complete outcome information died [4].

Cases are unevenly spread in place and time. About 75% are reported from three of the 36 states (Edo, Ondo and Ebonyi) [1], and in national data for 2018 to 2021, at least 75.0% of cases in each year except 2020 came from four states (Edo, Ondo, Ebonyi and Bauchi) [4]. Cases are reported all year round, with most from the last quarter of one year through the first quarter of the next [4], and the yearly peak falls within epidemiological weeks 4 to 10 [4]. Reported counts also depend on the surveillance system itself. A case is counted only after laboratory confirmation, so laboratory capacity directly affects the numbers reported [2], and because the national surveillance data are facility-based, people who do not seek hospital care, those who die at home and those without symptoms are missed [4]. As surveillance improves, forecasts of incidence may become useful for health planning [1]. Forecasting has not proved easy. In one modelling study, adding climatic variability lowered out-of-sample predictive error by 11% when tested retrospectively [1], yet the climate-driven model predicted weekly counts less well than its baseline when tested prospectively, with a 15% higher out-of-sample root mean squared error [1].

Several studies have tried to forecast Lassa fever in Nigeria. They have used a seasonal ARIMA model on cases from 2017 to 2023 [5], Facebook Prophet on the weekly reports of 2018 to 2025 [6], machine learning models on the weekly data of 2020 [7], and negative binomial regression on data from 2021 [8]. The study closest to ours compared nine methods for forecasting national weekly counts one week ahead by rolling-origin evaluation over 140 weeks, including naive persistence and a negative binomial model [9]. The negative binomial model had the lowest mean absolute error, but this result was not robust to adjustment for multiple comparisons [9]. Models of this kind must be chosen, fitted and maintained, and that takes statistical skills which a small surveillance team, hospital or state health department may not have.

Ready-made forecasting models, often called pretrained or time series foundation models, offer a different route. Chronos was introduced as a framework for pretrained probabilistic time series models, trained on a large collection of public datasets together with synthetic series [10]. On new datasets it had comparable and occasionally better zero-shot accuracy than methods trained specifically on them [10]. Zero-shot here means that the model forecasts a series it has never seen, without any additional training, adaptation or fine-tuning [11]. In public health, six such models were evaluated prospectively for real-time forecasting of weekly influenza and COVID-19 hospital admissions [12], using past data as context without fine-tuning [12]. For influenza, all but one beat the persistence baseline [12], although none matched the multi-model ensemble consistently across diseases, locations, rounds and metrics [12]. The authors described these models as a potential opportunity for operational forecasting, offering ready access to state-of-the-art approaches without the specialised expertise needed to build and maintain custom models [12].

Not every report has been favourable. The developers of Mantis, a foundation model that learns from simulated outbreaks and was tested on diseases including Ebola in the Democratic Republic of the Congo and cholera in Ethiopia, did not find the general-purpose models they tried, one of them Chronos, competitive with their own model or their other baselines [13]. In a benchmark of epidemic datasets, the advantage of foundation models became less consistent in small series with many zeros [14]. State-level Lassa fever counts are series of that kind, so good performance cannot be assumed.

We found no published evaluation of a pretrained, general-purpose forecasting model on Lassa fever. We therefore tested whether Chronos-3, run zero-shot [15], could forecast weekly confirmed Lassa fever cases in Nigeria 1 to 4 weeks ahead, nationally, in four states and in the remaining states combined. We compared its forecasts with persistence, with standard statistical models, including one chosen in real time as a team without a statistician might, and with an ensemble, and we asked whether its forecast ranges could warn of weeks with unusually high case counts and whether it could forecast the total number of cases in a whole 21-week season.

## 2. Methods

### 2.1. Surveillance data

We used weekly counts of laboratory-confirmed Lassa fever cases reported by the Nigeria Centre for Disease Control and Prevention (NCDC) from epidemiological week 1 of 2020 to week 46 of 2026, a series of 358 weeks. NCDC publishes these counts in its weekly Lassa fever situation reports, which are released only as PDF documents [16]. For 329 of the 358 weeks we took the counts from an open, machine-readable extraction of these reports maintained by the BioDivHealth group [17], which reads the report tables with a large language model (Google Gemini) and applies automatic consistency checks [17]. We filled the 29 missing weeks from the NCDC reports themselves and recorded the source of every value. We checked the completed series against the original reports for 18 weeks, and all 18 agreed, and against the cumulative totals printed in NCDC’s year-end reports; the differences ranged from 5 cases above to 25 below for the completed years (Table 1). NCDC also reported a week 53 for 2020, with 8 confirmed cases [16]. Our series leaves that week out, and we repeated the main comparison with it put back (Additional file 1). All data were aggregate public counts; no individual-level or identifiable information was used, and ethical approval was therefore not required.

**Table 1.** Confirmed Lassa fever cases per year in the study series, compared with NCDC’s cumulative totals, and cases by state.

| **Year** | **Study total** | **NCDC total** | **Difference** | **Ondo** | **Edo** | **Bauchi** | **Taraba** | **Other states** |
|---|---|---|---|---|---|---|---|---|
| 2020 | 1,182 | 1,181 | +1 | 418 | 383 | 52 | 59 | 279 |
| 2021 | 511 | 510 | +1 | 180 | 206 | 41 | 22 | 64 |
| 2022 | 1,042 | 1,067 | −25 | 354 | 267 | 146 | 31 | 244 |
| 2023 | 1,275 | 1,270 | +5 | 433 | 351 | 194 | 100 | 200 |
| 2024 | 1,308 | 1,309 | −1 | 406 | 287 | 253 | 110 | 252 |
| 2025 | 1,131 | 1,148 | −17 | 399 | 185 | 297 | 137 | 113 |
| 2026* | 1,184 | 1,226 | −42 | 451 | 126 | 282 | 133 | 192 |

Every year has 52 weeks; \*2026 runs to week 46. NCDC totals are the cumulative confirmed cases printed in its reports for week 52 (week 46 in 2026); for 2020 the figure covers weeks 1 to 52. State columns may add up to slightly more than the study total (see section 2.2).

### 2.2. State-level series

Lassa fever in Nigeria is concentrated in a few states, so we also forecast at state level. We built separate series for the four states with the most confirmed cases over the study period (Ondo, Edo, Bauchi and Taraba), which together accounted for 82% of cases, and a fifth series combining all other states. For 12 weeks in which the state table was missing or unreadable we divided the national count among the five series in proportion to their recent shares of cases; these weeks are flagged in the dataset, and we repeated the state-level evaluation without them (Additional file 1).

### 2.3. Forecasting design

We evaluated every method by forecasting as if standing at the end of each week, using only the counts reported up to that week, so that no forecast used counts from the weeks it was trying to predict. This was a retrospective evaluation on past data, not a real-time forecasting exercise. We used 199 consecutive weekly forecast origins, with the first forecast week running from week 1 of 2023 to week 43 of 2026, and at each origin forecast 1 to 4 weeks ahead, the lead times for the week-to-week planning of staff, beds and supplies that motivated the study. This gave 796 forecasts per method for each series, while the 156 weeks of 2020 to 2022 served only as history. For whole seasons we placed one origin at the end of week 47 in each of 2022, 2023, 2024 and 2025 and forecast the next 21 weeks, which spans the usual Lassa fever season. Every forecast gave a median and a range of likely values, expressed as 23 quantiles, the same set used in earlier multi-model forecast evaluations [18–20].

### 2.4. The forecasting tool and the comparison methods

Chronos-3 is a free, pretrained forecasting model that forecasts a series it has never seen, without any training on it [15]. We used its base size (473 million parameters) [15]. We settled on this size during the analysis rather than in advance, so results for all four sizes we tested are given in Additional file 1. The model received only the case history at each origin, and its settings were never changed. It ran on an ordinary laptop without a graphics card and took about eight minutes to make the 199 forecasts for all six series. Its training data end on 15 January 2025 [15]. Its published list of training sources names the US Centers for Disease Control and Prevention and Public Health Scotland among its providers [15], and we found no Nigerian or other African source in that list, so we analysed forecasts made after the cutoff separately.

We compared Chronos-3 with five references chosen to reflect what a small surveillance team could do, or to set a high bar. These were persistence, which repeats the last reported week and was the baseline of the US COVID-19 Forecast Hub [18]; a seasonal ARIMA model (SARIMA) fixed in advance, of the kind used as a baseline in an open dengue forecasting challenge [21]; real-time selection, in which at each origin we used whichever of four standard statistical models had the lowest error on earlier forecasts; the statistical model with the lowest error over the whole period, which no analyst could have identified in advance and which therefore favours the statistical models (best in hindsight); and an equal-weight average of Chronos-3 and the real-time choice (ensemble). The four statistical models were SARIMA, a negative binomial autoregression [22], an ARIMA model with Fourier terms for the yearly cycle, and exponential smoothing after seasonal decomposition (STL-ETS), each refitted from scratch at every origin (details in Additional file 1).

### 2.5. Measuring accuracy and testing differences

We scored each forecast with the weighted interval score (WIS), which extends the average absolute error to forecasts given as ranges [23]. It is expressed in cases per week, and lower is better. Relative WIS is the mean WIS of one method divided by that of another over the same forecasts, so a value below 1 means less error than the comparator [18]. We tested differences with the Diebold-Mariano test [24] with a small-sample correction [25], adjusted the five p-values within each series by Holm’s method [26], and calculated 95% confidence intervals by a block bootstrap. We set no margin for equivalence, so a non-significant difference is not evidence that two methods are equally accurate. Against the best model in hindsight we also compared rising, flat and falling weeks, the high season and the rest of the year, and forecasts made before and after the Chronos-3 training cutoff, and we ran robustness checks (Additional file 1). Finally, to judge the forecasts as a basis for outbreak alerts, we set an alert level at the 80th percentile of all weekly counts seen up to each origin, with the 90th percentile as a check, and counted hits, misses and false alarms when the forecast probability of exceeding the level was 0.5 or more.

### 2.6. Ethical considerations

The study used only publicly available, aggregate counts of Lassa fever cases, with no individual-level or identifiable information and no contact with patients. Ethics committee approval was therefore not required.

## 3. Results

### 3.1. Weekly Lassa fever counts

Annual totals of confirmed cases ranged from 511 in 2021 to 1,308 in 2024, with 1,182 in 2020, 1,042 in 2022, 1,275 in 2023, 1,131 in 2025 and 1,184 in 2026 up to week 46 (Table 1, Figure 1). Most cases came from a few states. Of the 7,647 cases in the state series, Ondo reported 2,641, Edo 1,805, Bauchi 1,265 and Taraba 592, so these four states together accounted for 82%, and the remaining states, combined as one series, accounted for 1,344. The burden shifted between states: Bauchi rose from 52 cases in 2020 to 297 in 2025, and Taraba from 59 to 137, while Edo fell from 383 to 185.

**Figure 1.**
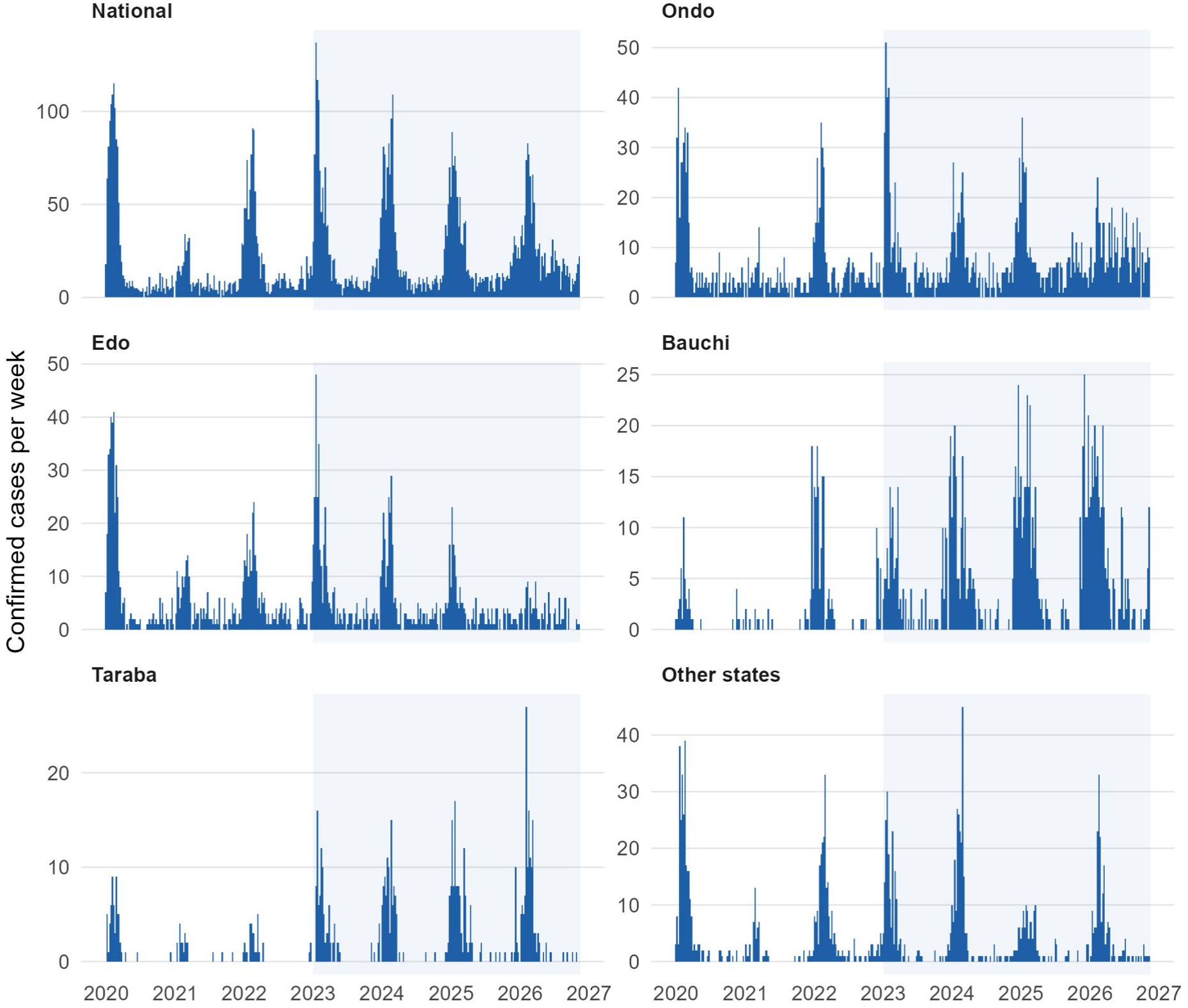
Weekly confirmed Lassa fever cases, nationally and by state, January 2020 to November 2026. Shaded area: period used to test the forecasts. Vertical scales differ between panels.

### 3.2. National short-term forecasts

Over the 796 national forecasts, Chronos-3 base had a mean WIS of 5.56 cases per week. The corresponding values were 8.09 for persistence, 6.33 for SARIMA, 6.42 for the real-time selected statistical model and 5.82 for the negative binomial autoregression, which was the best statistical model in hindsight (Tables 2 and 3). The four Chronos-3 sizes scored almost alike, between 5.55 and 5.59. Relative to persistence the WIS of Chronos-3 base was 0.69 (Holm-adjusted p = 0.002), and relative to SARIMA it was 0.88 (adjusted p = 0.025; Figure 2). Against real-time selection the relative WIS was 0.87, a difference that was nominally significant (p = 0.044) but not after adjustment (adjusted p = 0.131), and against the best statistical model in hindsight it was 0.96 (adjusted p = 0.758). The equal-weight ensemble of Chronos-3 base and the real-time selected model scored 5.74, slightly worse than Chronos-3 base alone. Error was higher four weeks ahead than one week ahead for all methods except the seasonal naive one. It rose from 4.62 one week ahead to 6.14 four weeks ahead for Chronos-3 base, compared with a rise from 5.95 to 9.93 for persistence and 5.73 to 6.61 for SARIMA. The central intervals of Chronos-3 base contained the observed count in 56% of forecasts at the 50% level, 88% at the 80% level and 97% at the 90% level, so its national intervals were slightly wider than necessary (Figure 3).

**Table 2.** Accuracy of national 1- to 4-week forecasts (796 forecasts per method)

| **Method** | **WIS, all** | **1 wk** | **2 wk** | **3 wk** | **4 wk** | **Median error** | **50% range** | **80% range** | **90% range** |
|---|---|---|---|---|---|---|---|---|---|
| Chronos-3 base | 5.56 | 4.62 | 5.45 | 6.03 | 6.14 | 8.84 | 56% | 88% | 97% |
| Chronos-3 small | 5.55 | 4.69 | 5.50 | 5.97 | 6.05 | 8.68 | 54% | 87% | 95% |
| Chronos-3 mini | 5.56 | 4.65 | 5.47 | 5.99 | 6.14 | 8.60 | 59% | 88% | 96% |
| Chronos-3 tiny | 5.59 | 4.71 | 5.50 | 6.01 | 6.13 | 8.59 | 57% | 86% | 96% |
| SARIMA | 6.33 | 5.73 | 6.34 | 6.66 | 6.61 | 10.03 | 50% | 84% | 94% |
| Negative binomial (NB-AR) | 5.82 | 4.89 | 5.89 | 6.26 | 6.23 | 9.15 | 56% | 84% | 93% |
| ARIMA with Fourier terms | 6.31 | 5.59 | 6.32 | 6.67 | 6.64 | 10.10 | 52% | 85% | 94% |
| STL-ETS | 6.71 | 5.97 | 6.66 | 7.09 | 7.12 | 10.61 | 44% | 71% | 85% |
| Persistence | 8.09 | 5.95 | 7.59 | 8.90 | 9.93 | 11.38 | 46% | 77% | 89% |
| Seasonal naive | 8.04 | 8.14 | 8.12 | 8.06 | 7.84 | 11.52 | 50% | 81% | 94% |

WIS: weighted interval score in cases per week, lower is better; shown overall and for each number of weeks ahead. Median error: mean absolute error of the forecast median. Range columns: share of observed counts that fell inside the forecast range of that nominal level.

**Table 3.** Chronos-3 base compared with five references, nationally and by state.

| **Series** | **Compared with** | **Chronos-3 WIS** | **Other WIS** | **Relative WIS (95% CI)** | **p** | **Adjusted p** |
|---|---|---|---|---|---|---|
| National | Persistence | 5.56 | 8.09 | 0.69 (0.60–0.79) | <0.001 | 0.002 |
|  | Fixed SARIMA | 5.56 | 6.33 | 0.88 (0.81–0.95) | 0.006 | 0.025 |
|  | Chosen in real time | 5.56 | 6.42 | 0.87 (0.77–0.97) | 0.044 | 0.131 |
|  | Best in hindsight: negative binomial | 5.56 | 5.82 | 0.96 (0.84–1.08) | 0.520 | 0.758 |
|  | Ensemble with Chronos-3 | 5.56 | 5.74 | 0.97 (0.91–1.03) | 0.379 | 0.758 |
| Ondo | Persistence | 2.67 | 3.43 | 0.78 (0.72–0.85) | <0.001 | 0.001 |
|  | Fixed SARIMA | 2.67 | 2.91 | 0.92 (0.86–0.97) | 0.003 | 0.010 |
|  | Chosen in real time | 2.67 | 2.80 | 0.95 (0.86–1.03) | 0.354 | 1.000 |
|  | Best in hindsight: negative binomial | 2.67 | 2.74 | 0.98 (0.87–1.07) | 0.665 | 1.000 |
|  | Ensemble with Chronos-3 | 2.67 | 2.63 | 1.02 (0.97–1.06) | 0.535 | 1.000 |
| Edo | Persistence | 1.77 | 2.43 | 0.73 (0.65–0.85) | 0.002 | 0.012 |
|  | Fixed SARIMA | 1.77 | 1.90 | 0.93 (0.80–1.04) | 0.227 | 0.909 |
|  | Chosen in real time | 1.77 | 1.86 | 0.95 (0.85–1.04) | 0.279 | 0.909 |
|  | Best in hindsight: ARIMA with Fourier terms | 1.77 | 1.81 | 0.98 (0.87–1.07) | 0.634 | 1.000 |
|  | Ensemble with Chronos-3 | 1.77 | 1.77 | 1.00 (0.94–1.05) | 0.924 | 1.000 |
| Bauchi | Persistence | 1.65 | 2.46 | 0.67 (0.62–0.73) | <0.001 | <0.001 |
|  | Fixed SARIMA | 1.65 | 1.93 | 0.85 (0.80–0.93) | 0.003 | 0.010 |
|  | Chosen in real time | 1.65 | 1.98 | 0.83 (0.76–0.92) | 0.005 | 0.014 |
|  | Best in hindsight: ARIMA with Fourier terms | 1.65 | 1.91 | 0.86 (0.79–0.95) | 0.011 | 0.017 |
|  | Ensemble with Chronos-3 | 1.65 | 1.77 | 0.93 (0.89–0.98) | 0.008 | 0.017 |
| Taraba | Persistence | 0.97 | 1.61 | 0.60 (0.53–0.68) | <0.001 | <0.001 |
|  | Fixed SARIMA | 0.97 | 1.08 | 0.90 (0.84–0.95) | 0.012 | 0.049 |
|  | Chosen in real time | 0.97 | 1.08 | 0.89 (0.84–0.95) | 0.027 | 0.082 |
|  | Best in hindsight: negative binomial | 0.97 | 1.07 | 0.91 (0.85–0.97) | 0.059 | 0.119 |
|  | Ensemble with Chronos-3 | 0.97 | 0.99 | 0.98 (0.94–1.01) | 0.326 | 0.326 |
| Other states | Persistence | 1.48 | 2.30 | 0.64 (0.55–0.79) | 0.004 | 0.020 |
|  | Fixed SARIMA | 1.48 | 1.69 | 0.88 (0.80–0.99) | 0.154 | 0.614 |
|  | Chosen in real time | 1.48 | 1.52 | 0.98 (0.90–1.09) | 0.632 | 1.000 |
|  | Best in hindsight: negative binomial | 1.48 | 1.44 | 1.03 (0.93–1.13) | 0.608 | 1.000 |
|  | Ensemble with Chronos-3 | 1.48 | 1.48 | 1.00 (0.96–1.06) | 0.928 | 1.000 |

Relative WIS below 1 means Chronos-3 base was more accurate. Other WIS: the WIS of the method in the second column. CI: confidence interval from a block bootstrap, not adjusted for multiple comparisons. p values are from Diebold-Mariano tests on 199 forecast origins; adjusted p values use Holm’s method across the five comparisons in each series.

**Figure 2.**
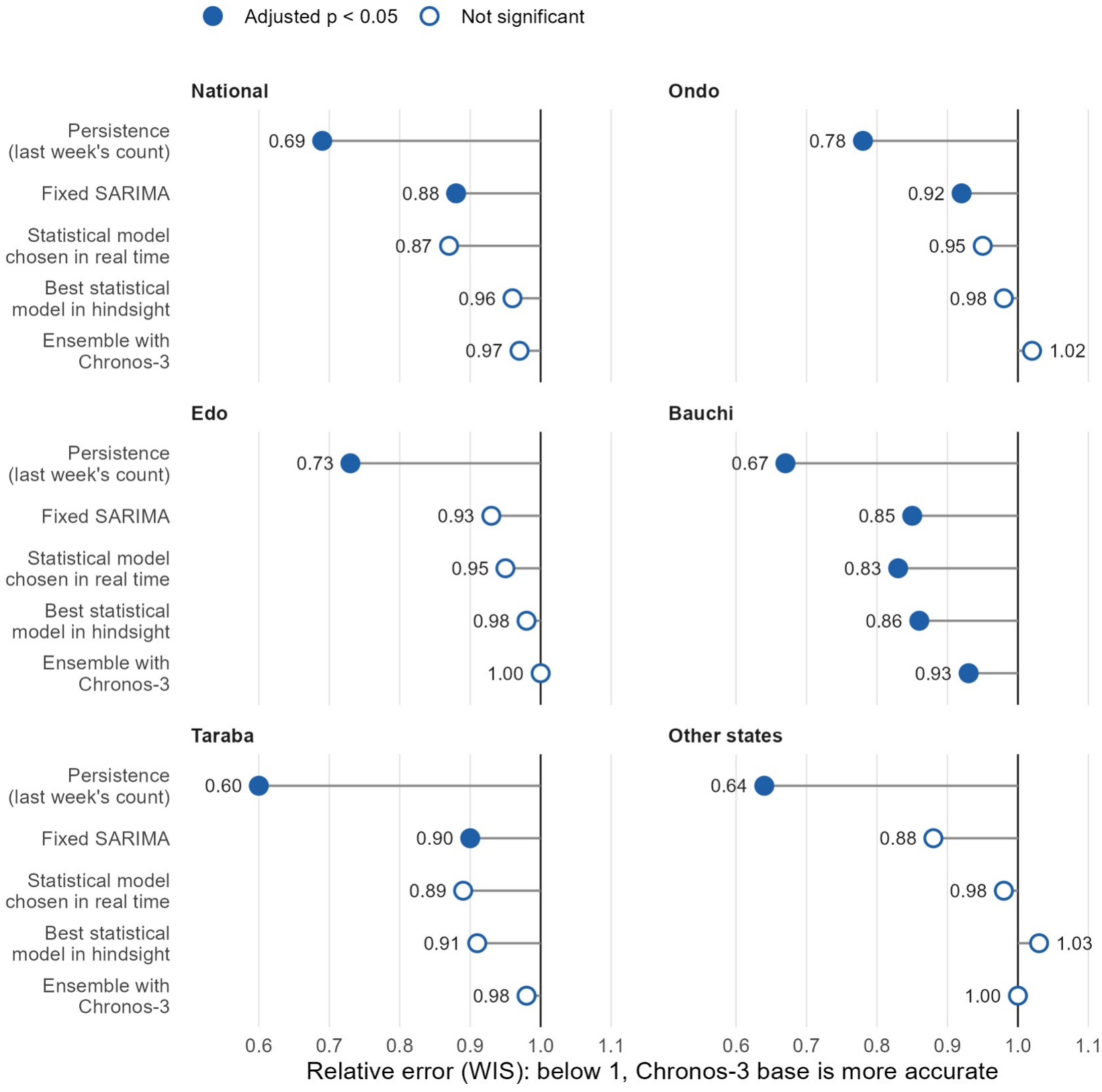
Error of Chronos-3 base relative to five references (relative weighted interval score, WIS). Values below 1 favour Chronos-3 base. Filled circles: p < 0.05 after Holm’s adjustment within each series.

**Figure 3.**
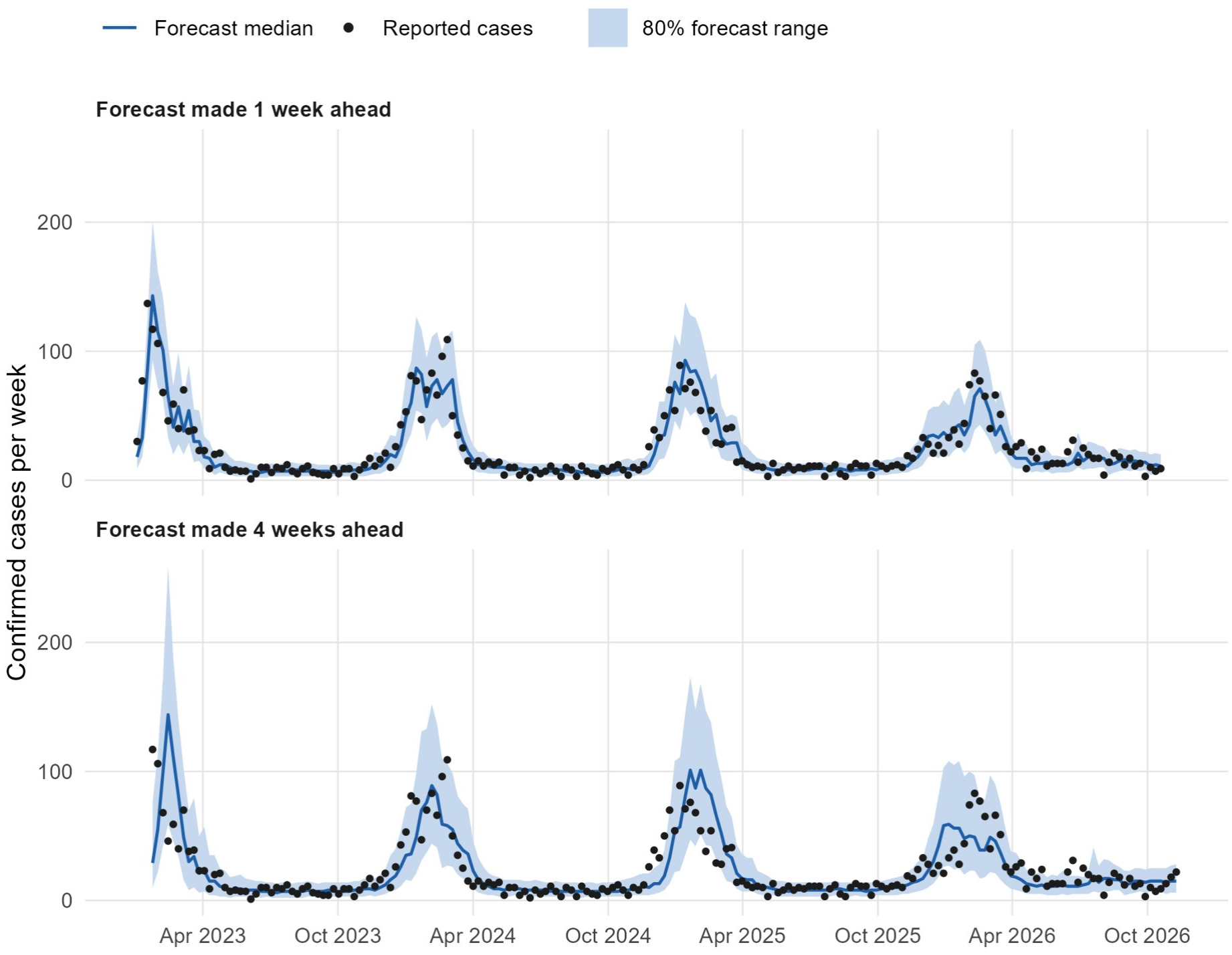
National forecasts from Chronos-3 base made 1 week and 4 weeks ahead, with the reported counts.

### 3.3. State short-term forecasts

In the four named states and the combined remaining states, Chronos-3 base had a mean WIS of 2.67 in Ondo, 1.77 in Edo, 1.65 in Bauchi, 0.97 in Taraba and 1.48 in the other states (Table 3, Figure 2; all methods and sizes are in Additional file 1, Table S1). It had lower WIS than persistence in all five series, with relative WIS from 0.60 in Taraba to 0.78 in Ondo (adjusted p from < 0.001 to 0.020 in the other states). Against SARIMA the relative WIS ranged from 0.85 in Bauchi to 0.93 in Edo. This difference held after adjustment in Ondo (adjusted p = 0.010), Bauchi (adjusted p = 0.010) and Taraba (adjusted p = 0.049), but not in Edo (adjusted p = 0.909) or the other states (relative WIS 0.88, adjusted p = 0.614). Against real-time selection the relative WIS lay between 0.83 and 0.98 and was significant only in Bauchi (adjusted p = 0.014). Against the best statistical model in hindsight, Chronos-3 base was better in Bauchi (0.86, adjusted p = 0.017), close to it in Ondo (0.98), Edo (0.98) and Taraba (0.91, adjusted p = 0.119), and slightly worse in the other states (1.03). The ensemble had lower WIS than Chronos-3 base only in Ondo (2.63 against 2.67) and tied with it in Edo and the other states; none of these differences was significant. In Bauchi, Chronos-3 base alone was better than the ensemble (relative WIS 0.93, adjusted p = 0.017). Average error can also hide how often a method wins. In Taraba, Chronos-3 base had the lower error in only 33% of individual forecasts against the best statistical model in hindsight, so its better average there came from a minority of weeks; the share was 46% in the other states and between 55% and 60% elsewhere.

### 3.4. When Chronos-3 did better or worse

Against the best statistical model in hindsight, the performance of Chronos-3 base depended on the direction of the epidemic (Table 4, Figure 4; p values in this section are unadjusted). In rising weeks its relative WIS was 0.79 nationally (p = 0.040) and between 0.81 and 0.90 in Ondo, Edo, Bauchi and Taraba, with the largest gain in Taraba (0.81, p < 0.001); in the other states it was 1.00. In falling weeks Chronos-3 base had higher WIS than the best statistical model in five of the six series, markedly so nationally (1.40, p = 0.051), in Ondo (1.61, p = 0.003) and in Taraba (1.63, p < 0.001) and only slightly in Edo (1.08) and the other states (1.09), while it remained better in Bauchi (0.75, p < 0.001). By season, the national relative WIS was 1.01 in the high season and 0.83 in the rest of the year. Nationally the relative WIS was 0.92 before the Chronos-3 training cutoff and 1.01 after it, and in the states it ranged from 0.86 to 1.07 before and from 0.83 to 1.02 after. There was no significant difference from the best statistical model in either period, and we did not test the change itself. Scoring on the log scale, removing the imputed state weeks, or putting week 53 of 2020 back into the series did not alter these conclusions (Additional file 1, Table S2).

**Table 4.** Relative WIS of Chronos-3 base against the best statistical model in hindsight, by type of week (unadjusted p value in brackets)

| **Subset** | **National** | **Ondo** | **Edo** | **Bauchi** | **Taraba** | **Other states** |
|---|---|---|---|---|---|---|
| Rising weeks | 0.79 (0.040) | 0.86 (0.028) | 0.90 (0.002) | 0.87 (0.285) | 0.81 (<0.001) | 1.00 (0.971) |
| Flat weeks | 0.97 (0.827) | 0.81 (0.045) | 0.95 (0.411) | 0.94 (0.888) | 0.86 (0.031) | 1.02 (0.662) |
| Falling weeks | 1.40 (0.051) | 1.61 (0.003) | 1.08 (0.952) | 0.75 (<0.001) | 1.63 (<0.001) | 1.09 (0.477) |
| High season (weeks 49–17) | 1.01 (0.796) | 1.08 (0.224) | 0.99 (0.851) | 0.86 (0.008) | 0.90 (0.029) | 1.04 (0.585) |
| Rest of year | 0.83 (0.088) | 0.84 (0.026) | 0.95 (0.005) | 0.88 (0.086) | 1.03 (0.373) | 0.96 (0.203) |
| Before training cutoff | 0.92 (0.290) | 1.00 (0.979) | 1.07 (0.198) | 0.89 (0.106) | 0.86 (0.064) | 1.03 (0.680) |
| After training cutoff | 1.01 (0.935) | 0.94 (0.584) | 0.85 (0.073) | 0.83 (0.056) | 0.97 (0.560) | 1.02 (0.705) |

Below 1, Chronos-3 base was more accurate. The best statistical model was the negative binomial model nationally and in Ondo, Taraba and the other states, and ARIMA with Fourier terms in Edo and Bauchi. Rising, flat and falling weeks are defined in Additional file 1 (section S8).

**Figure 4.**
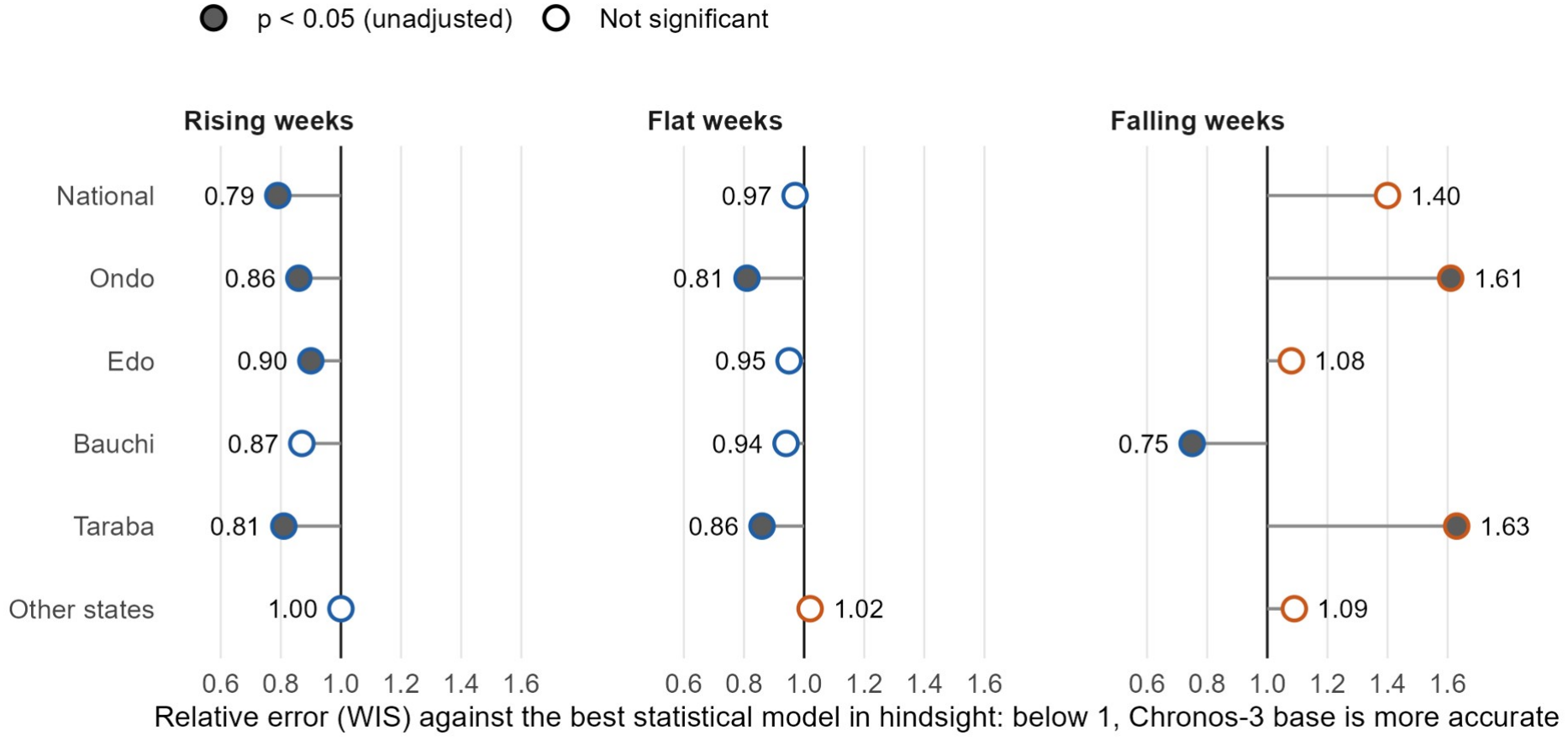
Error of Chronos-3 base relative to the best statistical model in hindsight when cases were rising, flat or falling. Values below 1 (blue) favour Chronos-3 base; values above 1 (orange) favour the statistical model.

### 3.5. Outbreak alerts

At the alert level set at the 80th percentile, 194 of the 796 national target weeks exceeded the level. Chronos-3 base had a Brier score of 0.051, against 0.054 for the negative binomial autoregression and 0.090 for persistence (Table 5). Issuing an alert when the forecast probability was 0.5 or more, it detected 167 of the 194 exceedances, missed 27 and raised 30 false alarms, close to the 169 hits and 30 false alarms of the negative binomial model and better than persistence, with 153 hits and 50 false alarms. At this level, in each state Chronos-3 base had a lower Brier score than persistence (p ≤ 0.019), and its Brier score was close to that of the best statistical model; none of these differences from the best statistical model was significant. At the stricter 90th-percentile level the two approaches traded misses for false alarms. Nationally the negative binomial model detected only 7 of 85 exceedances, with 2 false alarms, whereas Chronos-3 base detected 48 with 22 false alarms.

**Table 5.**
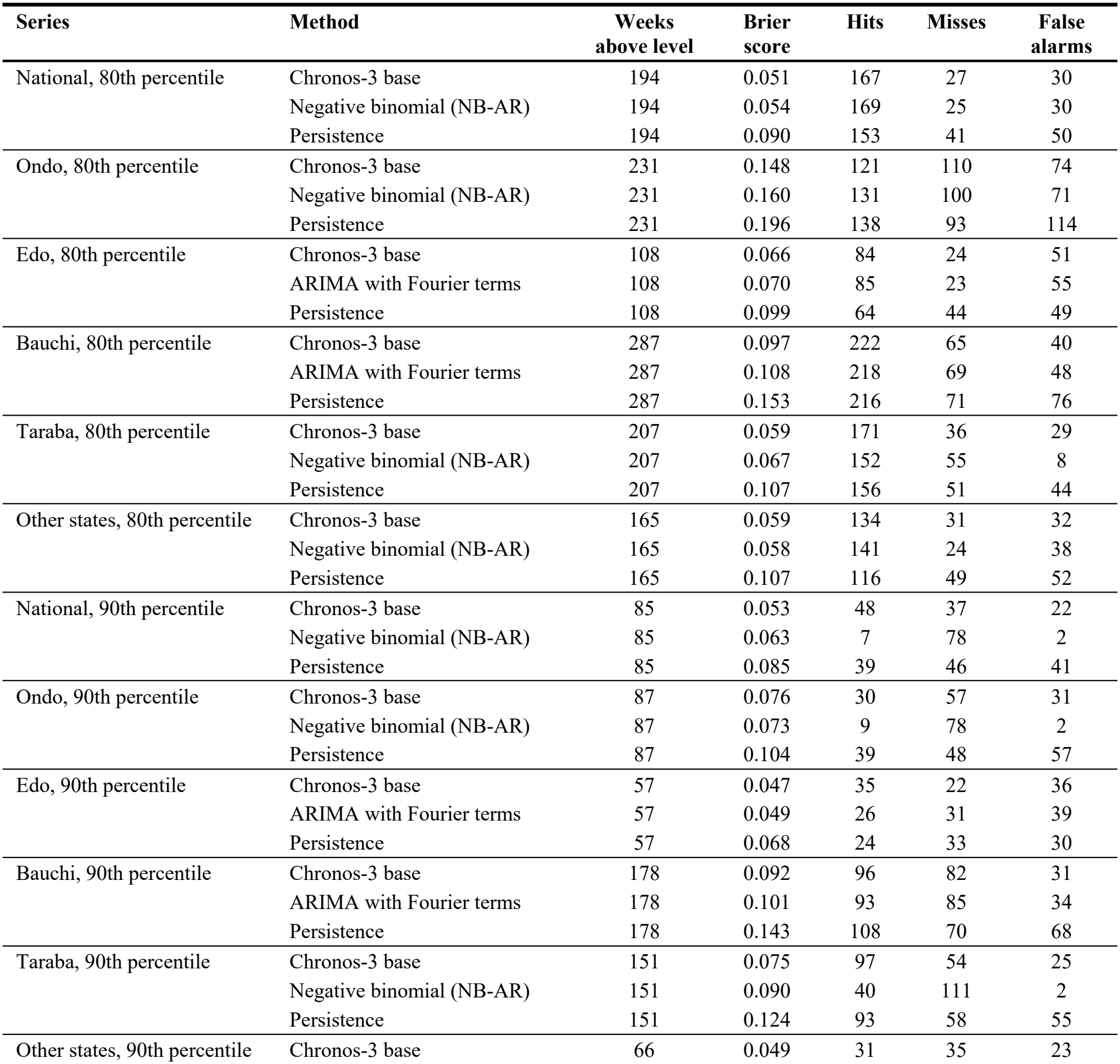
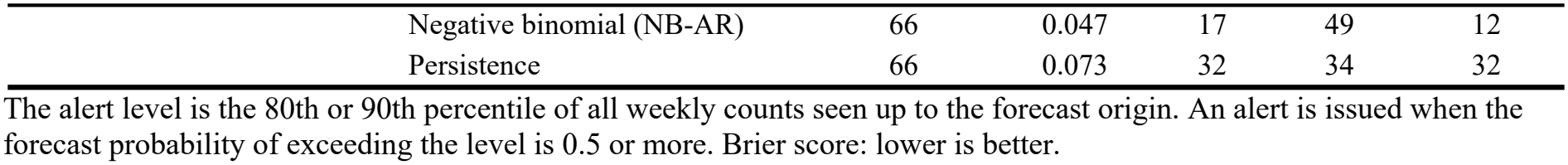
Forecasts as a basis for outbreak alerts (796 forecasts per series and method)

| **Series** | **Method** | **Weeks above level** | **Brier score** | **Hits** | **Misses** | **False alarms** |
|---|---|---|---|---|---|---|
| National, 80th percentile | Chronos-3 base | 194 | 0.051 | 167 | 27 | 30 |
|  | Negative binomial (NB-AR) | 194 | 0.054 | 169 | 25 | 30 |
|  | Persistence | 194 | 0.090 | 153 | 41 | 50 |
| Ondo, 80th percentile | Chronos-3 base | 231 | 0.148 | 121 | 110 | 74 |
|  | Negative binomial (NB-AR) | 231 | 0.160 | 131 | 100 | 71 |
|  | Persistence | 231 | 0.196 | 138 | 93 | 114 |
| Edo, 80th percentile | Chronos-3 base | 108 | 0.066 | 84 | 24 | 51 |
|  | ARIMA with Fourier terms | 108 | 0.070 | 85 | 23 | 55 |
|  | Persistence | 108 | 0.099 | 64 | 44 | 49 |
| Bauchi, 80th percentile | Chronos-3 base | 287 | 0.097 | 222 | 65 | 40 |
|  | ARIMA with Fourier terms | 287 | 0.108 | 218 | 69 | 48 |
|  | Persistence | 287 | 0.153 | 216 | 71 | 76 |
| Taraba, 80th percentile | Chronos-3 base | 207 | 0.059 | 171 | 36 | 29 |
|  | Negative binomial (NB-AR) | 207 | 0.067 | 152 | 55 | 8 |
|  | Persistence | 207 | 0.107 | 156 | 51 | 44 |
| Other states, 80th percentile | Chronos-3 base | 165 | 0.059 | 134 | 31 | 32 |
|  | Negative binomial (NB-AR) | 165 | 0.058 | 141 | 24 | 38 |
|  | Persistence | 165 | 0.107 | 116 | 49 | 52 |
| National, 90th percentile | Chronos-3 base | 85 | 0.053 | 48 | 37 | 22 |
|  | Negative binomial (NB-AR) | 85 | 0.063 | 7 | 78 | 2 |
|  | Persistence | 85 | 0.085 | 39 | 46 | 41 |
| Ondo, 90th percentile | Chronos-3 base | 87 | 0.076 | 30 | 57 | 31 |
|  | Negative binomial (NB-AR) | 87 | 0.073 | 9 | 78 | 2 |
|  | Persistence | 87 | 0.104 | 39 | 48 | 57 |
| Edo, 90th percentile | Chronos-3 base | 57 | 0.047 | 35 | 22 | 36 |
|  | ARIMA with Fourier terms | 57 | 0.049 | 26 | 31 | 39 |
|  | Persistence | 57 | 0.068 | 24 | 33 | 30 |
| Bauchi, 90th percentile | Chronos-3 base | 178 | 0.092 | 96 | 82 | 31 |
|  | ARIMA with Fourier terms | 178 | 0.101 | 93 | 85 | 34 |
|  | Persistence | 178 | 0.143 | 108 | 70 | 68 |
| Taraba, 90th percentile | Chronos-3 base | 151 | 0.075 | 97 | 54 | 25 |
|  | Negative binomial (NB-AR) | 151 | 0.090 | 40 | 111 | 2 |
|  | Persistence | 151 | 0.124 | 93 | 58 | 55 |
| Other states, 90th percentile | Chronos-3 base | 66 | 0.049 | 31 | 35 | 23 |
|  | Negative binomial (NB-AR) | 66 | 0.047 | 17 | 49 | 12 |
|  | Persistence | 66 | 0.073 | 32 | 34 | 32 |

The alert level is the 80th or 90th percentile of all weekly counts seen up to the forecast origin. An alert is issued when the forecast probability of exceeding the level is 0.5 or more. Brier score: lower is better.

### 3.6. Whole-season totals

The national totals for the four 21-week seasons were 976, 960, 911 and 857 cases, from 2022–23 to 2025–26. Chronos-3 base under-predicted the first three seasons by 27%, 22% and 16% and over-predicted the last by 4%, giving a mean absolute error in the season total of 163.5 cases, compared with 149.9 for the average of past years, 187.3 for SARIMA and 362.4 for the negative binomial autoregression (Table 6). Every method under-predicted the 2022–23 season, by between 24% for the average of past years and 58% for Chronos-3 mini. Measured by mean weekly WIS across the season, Chronos-3 small (10.8) and Chronos-3 base (10.9) scored best, followed by SARIMA (11.3), although four seasons are too few for these differences to be reliable. When Chronos-3 base forecast the season total directly, its mean absolute error was 108 cases and all four of its 80% ranges contained the observed total, but the ranges were wide, for example 361 to 1,373 cases for 2022–23.

**Table 6.** Forecasts of national whole-season totals made at week 47: error in the total as a share of the observed total.

| **Method** | **2022–23** | **2023–24** | **2024–25** | **2025–26** | **Mean absolute error (cases)** | **Weekly WIS** |
|---|---|---|---|---|---|---|
| Chronos-3 base | −27% | −22% | −16% | +4% | 163.5 | 10.9 |
| Chronos-3 small | −35% | −26% | −22% | 0% | 197.5 | 10.8 |
| Chronos-3 mini | −58% | −27% | −18% | −1% | 250.2 | 12.1 |
| Chronos-3 tiny | −57% | −29% | −24% | −1% | 267.2 | 12.1 |
| SARIMA | −38% | −18% | −14% | +10% | 187.3 | 11.3 |
| Negative binomial (NB-AR) | −52% | −43% | −34% | −26% | 362.4 | 13.0 |
| ARIMA with Fourier terms | −42% | −8% | −8% | +31% | 207.3 | 11.7 |
| STL-ETS | −35% | −1% | −5% | +43% | 190.8 | 12.3 |
| Average of past years | −24% | −18% | −11% | −11% | 149.9 | 12.1 |

Observed totals over the 21 weeks were 976, 960, 911 and 857 cases. Negative values mean the forecast was too low. Weekly WIS is the mean over the weeks of the four seasons. Totals are sums of weekly medians (Additional file 1, section S6).

## 4. Discussion

### 4.1 Main findings

A free pretrained model, given only past case counts and no local training, outperformed the statistical approaches that a surveillance team could realistically have used. Chronos-3 base had less error than persistence and than a fixed SARIMA model in all six series, significantly less than SARIMA nationally and in Ondo, Bauchi and Taraba. It also had lower error in all six series than a reference that chose, each week, the statistical model that had done best so far, although clearly so only in Bauchi. Even against the best statistical model identified in hindsight, which no team could have chosen in advance, it was clearly better in Bauchi and otherwise close. Nationally its advantage was largest in weeks when cases were rising, and at the 90th-percentile alert level it detected more exceedances than the best statistical model in every series, in four of them at the cost of more false alarms and without a significantly better overall probability score. It also had clear weaknesses. It was less accurate than the best statistical model in falling weeks in five of the six series, markedly so nationally and in Ondo and Taraba. Its intervals contained more of the observed counts than they should in the states, partly because of weeks with no cases. Four seasons were too few to show that it, or any method, can forecast whole-season totals reliably.

### 4.2. What this means for public health practice

For a district, state or hospital team, the relevant comparison is not with the best model in hindsight, which no one can know in advance, but with what the team can build and keep running. A seasonal ARIMA or negative binomial model has to be specified, checked and refitted for each series, with choices about transformation, seasonality and lags, and those choices need statistical training. Our real-time selection reference shows that even an analyst who switched between four such models as evidence accumulated would not have had a lower average error than Chronos-3 on these data. Chronos-3 needed none of these choices: one call with the same settings produced every forecast in this study, for the national and state series alike, on a laptop processor, and its output is a set of quantiles that can be read directly as ranges of likely case counts. The statistical models it was measured against included the kind that has done well on these data before. In an earlier rolling-origin comparison of nine methods on Nigerian Lassa fever data, a negative binomial model had the lowest mean absolute error, although that result did not survive adjustment for multiple comparisons [9]. In our real-time selection the negative binomial model was likewise the one chosen most often nationally and in Ondo, Taraba and the other states. Used in this way, such forecasts would be a planning aid for state and federal health agencies and for hospitals, to be read alongside the judgement of surveillance officers; they do not replace NCDC’s official outbreak alerts.

### 4.3. Comparison with other studies

Two recent evaluations of pretrained time-series models on epidemic data point in a similar direction. A prospective, real-time evaluation on weekly influenza and COVID-19 hospital admissions in the United States tested six such models zero-shot, with no fine-tuning [12]. For influenza, all of them except one beat a persistence baseline [12], but the best of them matched the multi-model ensemble only in some cases and not consistently across diseases, locations and metrics [12]. In its main season most of the influenza models did better in rising and stable phases than in falling ones [12], whereas the earlier season showed the reverse [12], so the weakness we saw in falling weeks may depend on the season as well as on the model. The same authors noted that these models give access to forecasting without specialist expertise, although the raw output of some of them needed correcting before it could be used [12]. A study of Hong Kong influenza surveillance data compared six pretrained models with regression and SARIMA models over one to four weeks ahead [27]. One week ahead, SARIMA, TimesFM and Chronos had similar WIS, with SARIMA’s the lowest [27], and at three weeks ahead Chronos was the only model with an R^2^ above 0.5 [27]. Together with ours, these studies suggest that pretrained models used without any fitting usually beat naive forecasts and are broadly competitive with standard statistical models, while combinations of many expert models remain hard to beat. A benchmark warning that the advantage of such models is less consistent in small series with many zeros [14] was only partly borne out here. The average gain over the best statistical model was largest in Bauchi and Taraba, where many weeks had no cases, but in Taraba it came from a minority of weeks. Our study adds Lassa fever, state-level series, and comparisons chosen to match what a small team could realistically run.

### 4.4. Limitations

Our data were counts of confirmed cases, which miss people who were never tested and depend on testing capacity and reporting practice. Most weekly counts came from an automated extraction that uses a language model to read the NCDC tables; we checked 18 of those weeks against the original reports and the annual totals against NCDC’s own, but not every week. We used the figure first published for each week rather than the data available in real time at each origin, so we could not evaluate the effect of reporting delays or later revisions, and 29 national weeks and 12 state weeks had to be filled or imputed. The evaluation covered one disease in one country, with 199 weekly origins and only four seasons, which is too few to judge season-level forecasts, and we do not know whether the results hold in other populations: the same approach could be tried in other endemic countries or for other diseases, but their series may differ in size, seasonality and reporting. The statistical comparators were standard specifications rather than models tuned by an expert for each series, which matches the situation we had in mind but means a skilled modeller could probably do better, for example by adding rainfall or temperature. Chronos-3 was likewise used without covariates and without its largest size. Its published list of training sources names no Nigerian or other African provider but nationally its small advantage over the best statistical model disappeared after its training cutoff, so we cannot rule out that related data were seen in training. The analysis plan was not registered in advance. Rising and falling weeks were defined from the counts that were later observed, so those results describe where errors fall and cannot be used to choose a model in advance. The subset analyses were exploratory and their p values unadjusted, and the alert levels were percentiles of our own choosing rather than the thresholds NCDC uses to declare an outbreak, so the alert results show how the forecasts behave rather than how an operational system would perform.

### 5. Conclusion

A free pretrained model, run on Nigeria’s weekly Lassa fever surveillance counts with no local training, gave more accurate 1- to 4-week forecasts than simple persistence and than a fixed seasonal ARIMA model in all six series, and kept pace with the best of four standard statistical models even when that model was chosen with hindsight. This offers surveillance teams without a statistician a practical route to short-term forecasts with ranges of likely case counts. Users should know that it can lag behind when an outbreak is waning and that it has not been shown to forecast season totals. Running it still needs basic programming, and we did not test how easily such teams could use it. The next step is to test it prospectively within NCDC’s weekly reporting cycle, against the official outbreak thresholds and with rainfall data added.

## Data Availability

The completed weekly series, with the source of every value, every forecast, the result tables and the analysis code are openly available on Zenodo (https://doi.org/10.5281/zenodo.25344394), under a CC BY 4.0 licence."

## Additional file

### Additional file 1: Table S1

Accuracy of all ten methods in all six series. **Table S2**. Main comparisons repeated with week 53 of 2020 included.

## Declarations

### Ethics approval and consent to participate

Not applicable. The study used publicly available, aggregate surveillance counts with no individual-level or identifiable information.

### Consent for publication

Not applicable.

### Availability of data and materials

The NCDC situation reports are public [16], as is the BioDivHealth extraction [17]. The completed weekly series, with the source of every value, every forecast, the result tables and the analysis code are openly available on Zenodo (https://doi.org/10.5281/zenodo.25344394), under a CC BY 4.0 licence.

### Competing interests

The authors declare that they have no competing interests.

### Funding

This research received no specific funding.

### Authors’ contributions

SIA conceived and designed the study, collected and processed the data, ran the analyses and wrote the first draft. BME contributed to the study design and interpretation and revised the manuscript. MYS contributed to the interpretation of the results from a surveillance and public health perspective and revised the manuscript. All authors read and approved the final version.

## Acknowledgements

We thank the Nigeria Centre for Disease Control and Prevention for publishing weekly Lassa fever data, and the BioDivHealth group for making its extraction of the reports openly available.

## Notes

### Competing Interest Statement

The authors have declared no competing interest.

