## Supplementary material for "A free, ready-made tool forecast Lassa fever cases in Nigeria more accurately than simple statistical methods: a retrospective evaluation of data from 2020 to 2026": Suplementary materials

### Additional file 1

Reference numbers refer to the reference list of the main paper.

### Supplementary methods

#### S1. Completing and checking the national series

Twenty-nine weeks were missing from the extraction, and we filled each of them from the NCDC reports, recording the source of every value in the dataset. For 2020 weeks 1 to 5 and 2026 weeks 35 to 46 we took the count stated in the highlights section of that week's report, and two weeks of 2022 (weeks 2 and 14) came from the text of their own reports. For six weeks (2021 weeks 21, 24, 30 and 32; 2022 week 23; 2024 week 16) NCDC's file was truncated, unreadable or misfiled on its server, so we used the following week's report, which states the previous week's figure. Two weeks (2022 weeks 19 and 20) were read from scanned page images, and the remaining two (2021 week 23 and 2022 week 21) were derived by subtraction from cumulative totals printed in later NCDC reports. The completed series held 7,633 confirmed cases, with a median of 11 per week (interquartile range 7 to 25; range 0 to 137). The 18 weeks compared with the original reports were a convenience sample, not a random one. Our total for 2026 was 42 cases (3.4%) below NCDC's cumulative figure at week 46. Differences of this kind are expected, because NCDC revises earlier weeks in later reports while our series keeps the figure first published for each week. Our series has 52 weeks for every full year and leaves out week 53 of 2020 (8 confirmed cases), so we repeated the main comparison with it put back (section S8).

#### S2. State-level series

State counts for 329 weeks came from the same BioDivHealth extraction. For 17 of the 29 gap weeks (2020 weeks 1 to 5 and 2026 weeks 35 to 46) we read the state counts from the state table in the NCDC report and took the count for other states as the national total minus the four named states. For the remaining 12 weeks the state table was missing or unreadable. There we divided the national count among the five series in proportion to each series' share of cases in the three weeks either side, using largest-remainder rounding so that the parts summed to the national total; where the report text named the states that reported cases, only those states received cases. In nine weeks the extracted state counts summed to one or two cases more than the extracted national total (14 cases in all), and we kept both as published rather than adjust either.

#### S3. Forecasting design

At each forecast origin a method saw the weekly counts up to the most recent week and nothing later. These were the counts in our completed dataset, not the data that were available on that date: some gaps were filled from later reports, and imputed state counts used the weeks on either side. The statistical models were refitted from scratch on this expanding history at every origin; Chronos-3 received the same history as input but was not trained on it. For whole-season forecasting the 21 weeks run through week 16 of the following year. The 23 quantile levels were 0.01, 0.025, 0.05, 0.10, 0.15, ..., 0.90, 0.95, 0.975 and 0.99 [18–20].

#### S4. Chronos-3

Chronos-3 is a family of pretrained time-series forecasting models released in five sizes [15]. It outputs quantiles for many future weeks at once [15]. We used four sizes: tiny (25 million parameters), mini (46 million), small (156 million) and base (473 million) [15]. The largest size was not tested. At each origin a model received the full case history up to that point, at most 354 weeks, with no covariates, calendar features or text, and it returned the 23 quantiles directly; negative values were set to zero. Each forecast was made as a separate input, with the library's cross-learning option switched off, so that no forecast could draw on series from later origins. The same settings were used for every series and origin, so nothing in the Chronos forecasts was tuned on the evaluation data. For the state series each size was run on each state separately; a joint run on all five series as one multivariate input, which

Chronos-3 also supports [15], gave similar accuracy on average but was better in Ondo (WIS 2.50 against 2.67) and worse in Bauchi (1.74 against 1.65), and we report the separate runs. Forecasts were run on a laptop without using its graphics card (Intel Core i7-11800H processor, 48 GB of memory), with chronos-forecasting 3.0.0 and PyTorch 2.15.0.

#### S5. Comparison methods

We compared Chronos-3 with two simple baselines and four statistical models, all of which produced the same 23 quantiles. Persistence forecast every future week as equal to the last observed week, and the seasonal naive method used the count for the same week one year earlier. For both, the quantiles were formed by adding the empirical quantiles of the method's own past errors at that horizon to the point forecast, truncated at zero. Persistence of this kind was one of nine methods compared by rolling-origin evaluation in an earlier study of Nigerian Lassa fever surveillance data [9]. The SARIMA model was fitted as SARIMA(1,0,1)(0,1,1) with a 52-week season. The negative binomial autoregression (NB-AR) conditions a negative binomial model on the previous period's count, as in earlier dengue forecasting work [22]. In our version, weekly counts followed a negative binomial distribution whose mean depended on the logarithm of the previous week's count plus one and on one pair of annual sine and cosine terms (period 52.18 weeks), and forecast distributions came from 2,000 simulated paths. The third model was a non-seasonal ARIMA with orders chosen automatically by the corrected Akaike information criterion and three pairs of Fourier terms for the yearly cycle, and the fourth applied exponential smoothing to the seasonally adjusted series after STL decomposition (STL-ETS). SARIMA, ARIMA with Fourier terms and STL-ETS were fitted to log(count + 1), and their quantiles were back-transformed with negative values set to zero. For whole seasons we added an average-of-past-years benchmark, formed from the quantiles of the counts 52, 104 and up to 260 weeks before each target week (two to five values); persistence and the seasonal naive method were not evaluated for whole seasons. All four statistical models were refitted at every origin in R 4.6.1 using the forecast (version 9.0.2) and MASS (version 7.3.65) packages.

#### S6. Forecast scoring

The weighted interval score (WIS) approximates the continuous ranked probability score [23]. It splits into a measure of sharpness and penalties for over- and underprediction [23]. We report the sharpness part as dispersion, the width of the forecast distribution. From the 23 quantiles we took the median and 11 central prediction intervals, from 98% down to 10%. The score of each interval with nominal level $(1 - \alpha)$ was weighted by $\alpha/2$, the absolute error of the median by one half, and the weighted sum was divided by 11.5. We also report the absolute error of the median and the empirical coverage of the central 50%, 80%, 90% and 95% intervals, that is, the share of forecasts whose interval contained the observed count. For whole seasons, each method's total was the sum of its 21 weekly medians, which tends to understate the total when counts are skewed. Chronos-3 can also forecast a total directly, and we report that result separately because the other methods had no equivalent.

#### S7. Reference comparisons and statistical tests

The references were persistence; SARIMA, as a single standard model fixed in advance; real-time selection, in which at each origin we used the statistical model with the lowest mean WIS on earlier forecasts whose target week had already been observed, starting with SARIMA when no such forecasts existed; the statistical model with the lowest mean WIS over the whole evaluation period for that series; and an equal-weight ensemble that averaged, quantile by quantile, the forecasts of Chronos-3 base and the real-time selected model. The EPIFORGE reporting guideline names the Diebold-Mariano test as one example of a formal statistical comparison of forecasts [28]. The loss at each origin was the mean WIS over the four horizons, and the test was applied to the 199 differences between two methods. Because forecasts from neighbouring origins cover overlapping weeks, the variance of the mean difference included autocovariances up to lag 3. We used a normal reference distribution; negative statistics favour Chronos-3. We calculated a 95% confidence interval for each relative WIS by resampling the 199 origins in blocks of 12 consecutive weeks (5,000 resamples); these intervals are not adjusted for multiple comparisons.

#### S8. Sensitivity, subset and outbreak-alert analyses

The subset and sensitivity analyses compared Chronos-3 base with the best statistical model in hindsight for each series, the strictest of the references. We repeated the comparison for origins after the Chronos-3 training cutoff (92 origins, the first forecasting from the week beginning 20 January 2025), for target weeks in the high season (epidemiological weeks 49 to 17) and in the rest of the year, and for rising, falling and flat weeks. A week was classed as rising when its observed count exceeded 1.25 times the mean of the four weeks before the origin plus one, as falling when the count was below 0.75 times that mean minus one, and as flat otherwise. We also rescored all forecasts on the log(count + 1) scale, so that the largest outbreak weeks would not dominate the comparison, and repeated the state comparisons after removing the 12 imputed state weeks, both as targets and when they fell in the four weeks before an origin. We also reran Chronos-3 base and the four statistical models on all six series with week 53 of 2020 included. In the subset analyses the loss at each origin was averaged over the horizons that fell in the subset and origins were treated as consecutive, so those p values are approximate. The probability that a target week would exceed the alert level was read from each forecast's quantiles by linear interpolation and scored with the Brier score.

**Table S1.** Accuracy of 1- to 4-week forecasts by series and method (796 forecasts each)

| Series | Method | WIS | Width | Over | Under | Median error | 50% | 80% | 90% |
|---|---|---|---|---|---|---|---|---|---|
| National | Chronos-3 base | 5.56 | 2.44 | 1.26 | 1.86 | 8.84 | 56% | 88% | 97% |
| | Chronos-3 small | 5.55 | 2.21 | 0.97 | 2.37 | 8.68 | 54% | 87% | 95% |
| | Chronos-3 mini | 5.56 | 2.44 | 1.06 | 2.07 | 8.60 | 59% | 88% | 96% |
| | Chronos-3 tiny | 5.59 | 2.24 | 0.98 | 2.37 | 8.59 | 57% | 86% | 96% |
| | SARIMA | 6.33 | 2.98 | 1.18 | 2.17 | 10.03 | 50% | 84% | 94% |
| | Negative binomial (NB-AR) | 5.82 | 2.27 | 0.40 | 3.15 | 9.15 | 56% | 84% | 93% |
| | ARIMA with Fourier terms | 6.31 | 2.85 | 1.72 | 1.74 | 10.10 | 52% | 85% | 94% |
| | STL-ETS | 6.71 | 2.45 | 2.06 | 2.20 | 10.61 | 44% | 71% | 85% |
| | Persistence | 8.09 | 1.75 | 3.17 | 3.16 | 11.38 | 46% | 77% | 89% |
| | Seasonal naive | 8.04 | 2.10 | 2.98 | 2.95 | 11.52 | 50% | 81% | 94% |
| Ondo | Chronos-3 base | 2.67 | 1.10 | 0.49 | 1.09 | 4.08 | 59% | 85% | 96% |
| | Chronos-3 small | 2.66 | 1.04 | 0.43 | 1.20 | 4.07 | 58% | 85% | 96% |
| | Chronos-3 mini | 2.65 | 1.07 | 0.44 | 1.14 | 4.01 | 58% | 85% | 96% |
| | Chronos-3 tiny | 2.69 | 1.06 | 0.43 | 1.21 | 4.06 | 59% | 85% | 95% |
| | SARIMA | 2.91 | 1.21 | 0.40 | 1.30 | 4.54 | 51% | 81% | 92% |
| | Negative binomial (NB-AR) | 2.74 | 0.98 | 0.21 | 1.54 | 4.23 | 59% | 82% | 91% |
| | ARIMA with Fourier terms | 2.85 | 1.10 | 0.48 | 1.27 | 4.40 | 48% | 81% | 89% |
| | STL-ETS | 3.20 | 1.08 | 0.82 | 1.31 | 4.89 | 42% | 70% | 82% |
| | Persistence | 3.43 | 0.83 | 1.29 | 1.31 | 4.99 | 49% | 74% | 89% |
| | Seasonal naive | 3.97 | 0.96 | 1.54 | 1.47 | 5.96 | 44% | 77% | 93% |
| Edo | Chronos-3 base | 1.77 | 0.76 | 0.52 | 0.49 | 2.83 | 59% | 89% | 98% |
| | Chronos-3 small | 1.71 | 0.71 | 0.43 | 0.57 | 2.72 | 60% | 89% | 98% |
| | Chronos-3 mini | 1.78 | 0.75 | 0.44 | 0.59 | 2.81 | 59% | 90% | 98% |
| | Chronos-3 tiny | 1.75 | 0.72 | 0.41 | 0.62 | 2.76 | 62% | 89% | 98% |
| | SARIMA | 1.90 | 0.85 | 0.53 | 0.52 | 3.01 | 44% | 77% | 88% |
| | Negative binomial (NB-AR) | 1.82 | 0.74 | 0.42 | 0.67 | 2.89 | 55% | 85% | 93% |
| | ARIMA with Fourier terms | 1.81 | 0.74 | 0.49 | 0.58 | 2.85 | 43% | 73% | 86% |
| | STL-ETS | 2.03 | 0.64 | 0.67 | 0.72 | 3.18 | 30% | 63% | 77% |
| | Persistence | 2.43 | 0.65 | 0.94 | 0.84 | 3.60 | 55% | 84% | 91% |
| | Seasonal naive | 2.57 | 0.66 | 1.21 | 0.71 | 3.79 | 62% | 82% | 92% |
| Bauchi | Chronos-3 base | 1.65 | 0.72 | 0.11 | 0.82 | 2.57 | 74% | 90% | 96% |
| | Chronos-3 small | 1.70 | 0.71 | 0.10 | 0.89 | 2.64 | 74% | 90% | 96% |
| | Chronos-3 mini | 1.72 | 0.75 | 0.13 | 0.84 | 2.72 | 73% | 91% | 97% |
| | Chronos-3 tiny | 1.74 | 0.70 | 0.13 | 0.92 | 2.76 | 71% | 90% | 96% |
| | SARIMA | 1.93 | 0.68 | 0.16 | 1.09 | 2.85 | 52% | 80% | 87% |
| | Negative binomial (NB-AR) | 2.19 | 0.57 | 0.01 | 1.61 | 3.46 | 56% | 76% | 84% |
| | ARIMA with Fourier terms | 1.91 | 0.70 | 0.27 | 0.94 | 2.78 | 44% | 78% | 86% |
| | STL-ETS | 1.95 | 0.57 | 0.30 | 1.08 | 2.85 | 37% | 67% | 80% |
| | Persistence | 2.46 | 0.26 | 1.07 | 1.13 | 3.42 | 40% | 67% | 82% |
| | Seasonal naive | 2.24 | 0.38 | 0.66 | 1.20 | 3.20 | 48% | 79% | 90% |
| Taraba | Chronos-3 base | 0.97 | 0.33 | 0.08 | 0.56 | 1.48 | 75% | 90% | 96% |
| | Chronos-3 small | 0.98 | 0.32 | 0.07 | 0.59 | 1.50 | 74% | 90% | 96% |
| | Chronos-3 mini | 1.01 | 0.36 | 0.08 | 0.56 | 1.52 | 75% | 92% | 97% |
| | Chronos-3 tiny | 1.04 | 0.34 | 0.07 | 0.62 | 1.55 | 75% | 90% | 95% |
| | SARIMA | 1.08 | 0.27 | 0.12 | 0.69 | 1.57 | 55% | 78% | 87% |
| | Negative binomial (NB-AR) | 1.07 | 0.25 | 0.02 | 0.80 | 1.62 | 71% | 82% | 88% |

| Series | Method | WIS | Width | Over | Under | Median error | 50% | 80% | 90% |
|---|---|---|---|---|---|---|---|---|---|
| | ARIMA with Fourier terms | 1.12 | 0.26 | 0.19 | 0.67 | 1.65 | 49% | 71% | 81% |
| | STL-ETS | 1.15 | 0.22 | 0.19 | 0.74 | 1.61 | 42% | 69% | 77% |
| | Persistence | 1.61 | 0.10 | 0.75 | 0.76 | 2.04 | 45% | 74% | 81% |
| | Seasonal naive | 1.46 | 0.13 | 0.47 | 0.86 | 1.86 | 54% | 75% | 85% |
| Other states | Chronos-3 base | 1.48 | 0.63 | 0.22 | 0.63 | 2.36 | 76% | 92% | 97% |
| | Chronos-3 small | 1.51 | 0.57 | 0.20 | 0.74 | 2.37 | 74% | 90% | 97% |
| | Chronos-3 mini | 1.54 | 0.61 | 0.21 | 0.72 | 2.40 | 74% | 90% | 98% |
| | Chronos-3 tiny | 1.56 | 0.58 | 0.21 | 0.78 | 2.42 | 74% | 90% | 97% |
| | SARIMA | 1.69 | 0.64 | 0.41 | 0.64 | 2.65 | 50% | 82% | 91% |
| | Negative binomial (NB-AR) | 1.44 | 0.63 | 0.18 | 0.64 | 2.27 | 76% | 91% | 96% |
| | ARIMA with Fourier terms | 1.48 | 0.53 | 0.35 | 0.60 | 2.34 | 47% | 81% | 91% |
| | STL-ETS | 1.82 | 0.47 | 0.50 | 0.85 | 2.73 | 39% | 68% | 81% |
| | Persistence | 2.30 | 0.34 | 1.01 | 0.96 | 3.12 | 59% | 82% | 90% |
| | Seasonal naive | 2.42 | 0.40 | 1.05 | 0.96 | 3.29 | 61% | 86% | 92% |

WIS: weighted interval score, the sum of Width (dispersion), Over (overprediction penalty) and Under (underprediction penalty); small differences are rounding. Median error: mean absolute error of the median. Percent columns: share of observed counts inside the forecast range of that level.

**Table S2.** Relative WIS of Chronos-3 base with and without week 53 of 2020 (unadjusted p value in brackets)

| Series | Compared with | Without week 53 (main analysis) | With week 53 |
|---|---|---|---|
| National | Fixed SARIMA | 0.88 (0.006) | 0.88 (0.006) |
| | Chosen in real time | 0.87 (0.044) | 0.89 (0.065) |
| | Best in hindsight | 0.96 (0.520) | 0.94 (0.398) |
| Ondo | Fixed SARIMA | 0.92 (0.003) | 0.89 (<0.001) |
| | Chosen in real time | 0.95 (0.354) | 0.94 (0.240) |
| | Best in hindsight | 0.98 (0.665) | 0.96 (0.505) |
| Edo | Fixed SARIMA | 0.93 (0.227) | 0.94 (0.314) |
| | Chosen in real time | 0.95 (0.279) | 0.95 (0.321) |
| | Best in hindsight | 0.98 (0.634) | 0.97 (0.550) |
| Bauchi | Fixed SARIMA | 0.85 (0.003) | 0.84 (0.006) |
| | Chosen in real time | 0.83 (0.005) | 0.83 (0.005) |
| | Best in hindsight | 0.86 (0.011) | 0.87 (0.010) |
| Taraba | Fixed SARIMA | 0.90 (0.012) | 0.89 (0.006) |
| | Chosen in real time | 0.89 (0.027) | 0.87 (0.010) |
| | Best in hindsight | 0.91 (0.059) | 0.90 (0.047) |
| Other states | Fixed SARIMA | 0.88 (0.154) | 0.93 (0.274) |
| | Chosen in real time | 0.98 (0.632) | 0.97 (0.604) |
| | Best in hindsight | 1.03 (0.608) | 1.02 (0.659) |

Week 53 of 2020 had 8 confirmed cases (Edo 5, Bauchi 1, other states 2). All models were rerun with the week included.
